# Contributions of functional near-infrared spectroscopy to early intervention for infants with hearing loss I: Infants diagnosed with auditory neuropathy

**DOI:** 10.64898/2026.12.01.26369249

**Authors:** Colette M. McKay, Julia Wunderlich, Monica Fakhry, Katherine R. Henshall, Darren Mao, Gautam Balasubramanian, Demi X. Gao

## Abstract

**Objectives:** Detrimental delays in intervention for infants diagnosed with auditory neuropathy (AN) are related to the effect of AN on the typically-used auditory brainstem responses (ABRs), making it difficult to establish how much an infant can hear and how significantly their speech perception may be affected. In this study, we explored the benefits to clinical management of these infants of using functional near-infrared spectroscopy (fNIRS) to assess detection and discrimination of speech sounds.

**Design:** Sixty-one paediatric audiologists were recruited. Thirteen AN infant case studies were constructed describing audiological test results immediately after diagnosis. Each case was sent to a panel of 6 or more audiologists in two versions at different times and with different infant identity: one with only the standard test results and one with standard plus fNIRS test results. Audiologists were asked to rate their confidence in three questions: Q1) “If this child had hearing aid/s, in your opinion, would they benefit from them?”; Q2) “Assuming that you did recommend hearing aid/s for this child, how confident would you be that your prescribed gains would be optimal for this child?”; and Q3) “Do you think this child would benefit from cochlear implant(s)?”. We tested the three hypotheses that confidence in each answer would be increased when fNIRS functional information included compared to when only standard test results were included. An additional infant case after hearing aid fitting was included as a separate illustrative case.

**Results:** For all three questions confidence in the answers increased significantly when fNIRS test results were included: Q1: n = 13, p < 0.003; Q2: n = 13, p < 0.0001; Q3: n = 13, p = 0.004. For the additional infant who wore hearing aids, confidence increased significantly (n = 7, p = 0.036) in the direction of “no” answer when answering the question “Based on all the information provided about how the child hears with their hearing aid(s), is the hearing aid adequately programmed for the child?”.

**Conclusions:** The results illustrate the potential benefit of fNIRS testing for enabling earlier intervention for infants with auditory neuropathy, thus improving their potential language development and quality of life.

## INTRODUCTION

AN (otherwise known as auditory neuropathy spectrum disorder – ANSD) represents approximately 10% to 15% of permanent childhood hearing loss (Berlin, 1999; Cone-Wesson & Rance, 2000), and is defined by the preservation of outer hair cell function, evidenced by the presence of otoacoustic emissions or cochlear microphonics, and absent or severely disordered ABR. Early intervention for infants diagnosed with auditory neuropathy (AN) presents a unique challenge in paediatric audiology clinics. Unlike for infants with typical sensory hearing loss (SHL), Auditory Brainstem Responses (ABRs) can neither predict an optimal hearing aid gain, nor predict whether a hearing aid or a cochlear implant would provide optimal functional benefit. Without this important information, clinicians and families are forced to wait until infants are developmentally ready for behavioural assessments, resulting in detrimental delays in their intervention. This paper evaluates the benefit of functional near-infrared spectroscopy (fNIRS) technology for clinical decision-making for infants with AN by providing functional hearing information. fNIRS is a non-invasive neuroimaging technique that can be used to measure hemodynamic changes in the cortex in response to sounds, or in response to discrimination between sounds. Using this technology, we aim to reduce the age at which infants can be fitted with best-practice hearing devices by providing audiologists with clinical information critically needed to assist with early and informed management decisions.

Current management protocols for infants with hearing loss generally recommend an initial trial with appropriately fit hearing aids (HAs). However, the efficacy of HAs in the AN population is notably unpredictable: longitudinal data suggest that up to 50% of children demonstrate improved speech recognition with acoustic amplification, while the remaining 50% derive limited-to-no benefit (Ching et al., 2013; Rance et al., 1999) due to difficulty with speech sound discrimination. In addition, only when these children fail to demonstrate adequate development of speech and language despite consistent HA use, are they referred for CI candidacy evaluation.

Cochlear implants can improve neural synchrony by providing direct electrical stimulation to the auditory nerve, bypassing dysfunctional inner hair cell synapses. The critical question for clinicians is the timing and selection of these devices. Data from the LOCHI study (Ching et al., 2013) indicate that the mean age of cochlear implantation in Australian children with AN is 18.2 months, compared 13 months for those with SHL. This delay is usually a consequence of the time required to confirm behavioural thresholds and evaluate developmental progress with a hearing aid trial. For infants with AN, this extended period of “active observation” may lead to prolonged auditory deprivation during the sensitive window of neuroplasticity for language development (Kral et al., 2025).

There is, therefore, a profound clinical need in the AN population for objective measures in early infancy that can

a. estimate hearing thresholds, thus enabling hearing aid prescriptions and
b. evaluate cortical-level discrimination of speech sounds, thus enabling earlier decisions to refer for cochlear implantation.

The Auditory Steady-State Responses (ASSR) and Cortical Auditory Evoked Potentials (CAEPs) have been explored as measures that may provide information about hearing levels in the absence of a click-evoked ABR. Although ASSR, like ABR, relies on neural synchrony at the brainstem level, it can be less affected by AN than ABR. However, several papers have shown very poor or absent correlation of ASSR and behavioural thresholds (Jafari et al., 2009; Lu et al., 2019). Additionally, ASSR can be subject to false responses at levels of 80 dB HL or more due to electrical artifact from the signal (Small & Stapells, 2004). CAEPs are less affected by AN than either of ABR or ASSR, being a relatively slow response, and one pilot study has shown CAEP thresholds within 10 dB of behavioural thresholds (Cardon & Sharma, 2021) in a case series. However, a CAEP response is not always present in a third or more of infants with AN (Emami & Abdoli, 2019; Rance et al., 2002). Rance et al. (2002) found that absent CAEPs were associated with more severe speech discrimination ability. Additionally, CAEP testing is challenging in very young infants, due to the need for a quiet and awake response state and due to the variable morphology associated with developmental state. ASSR and/or CAEP are therefore not commonly used in clinical audiology settings for hearing threshold determination. An exception is in Hearing Australia clinics, where both these measures are used to provide as much information as possible about the hearing sensitivity of these infants. In summary, ASSR and CAEP responses, when present, can provide valuable additional information to the audiologist for infants with AN by at least providing an upper limit to hearing thresholds, but pose technical challenges and are unreliable hearing threshold predictors in individual infants.

Two cortical electrophysiological methods are commonly used in research studies to measure speech sound discrimination (Martin et al., 2008). The acoustic change complex (ACC) is a cortical response to a change in a continuous stimulus, where onset responses to both the stimulus and to the change in the stimulus can be seen. Many research studies have compared ACC features with speech feature discrimination in infants (e.g. Chen & Small, 2015; Uhler et al., 2018). Most studies report that ACC can be robustly obtained provided that the participant is awake and has robust cortical evoked responses. However, Kumar et al. (2020) found increased latency and lower amplitude of ACC in patients with AN compared to SHL. Mis-match negativity (MMN) is a small difference (negativity) between the cortical responses to the same sound when presented as an oddball or standard stimulus in an oddball paradigm. Mismatch negativity can be elicited in the sleep state (Uhler et al., 2018). While early studies could not show a clinically useful reliability for detecting MMN in individual patients (Martin et al., 2008), more recently, the mismatch response (MMR) has been proposed, in which *any* significant difference between the responses to the standard and deviant stimuli are measured, where the difference can be at any latency or in any direction. While this strategy can greatly increase chance of finding a “statistically significant difference” between standard and deviant responses in individuals, it must also greatly increase the potential for false positive responses and pose difficulty in interpretation. In summary, ACC and MMN (or MMR) pose challenges in interpretation and low clinical reliability for individual discrimination assessment, particularly for infants with AN.

fNIRS is a brain imaging technology that has been extensively used in paediatric populations to study early language processing in groups of normal-hearing infants (e.g. Alexopoulos et al., 2022; Flo et al., 2019; Quaresima et al., 2012; Taga et al., 2018). For use in clinical settings, however, fNIRS test protocols and analysis techniques need to be robust and accurate enough for testing individual infants. Recent research has advanced fNIRS for clinical use, by developing fNIRS protocols (Lee et al., 2025; Lee et al., 2024) and analysis techniques (McKay et al., 2023) to determine whether an infant can detect sound at different levels and can discriminate between speech sounds with clinically relevant accuracy. This functional information can help audiologists to determine a) whether to recommend a hearing aid; b) how much gain is needed: c) whether a cochlear implant is likely to be more beneficial than a hearing aid; and d) how to objectively program a cochlear implant. fNIRS thus offers a promising solution to these clinical challenges for infants with AN. Importantly, since fNIRS only relies on gross neural activity in areas of the cortex and not on fine temporal characteristics of individual electrical neural responses, fNIRS testing in infants with AN is not expected to be less reliable than that for testing infants with normal hearing or other types of hearing loss.

This paper describes a clinical trial in which we tested the hypothesis that access to additional clinical information provided by fNIRS test results increases the confidence of audiologists when making clinical management decisions for infants diagnosed with AN. Case studies of individual infants with AN, along with a questionnaire, were presented to expert panels of audiologists, who were required to respond with their opinions about management decisions and their confidence in their answers.

## METHODS AND MATERIALS

The study was given ethical approval by the Royal Children’s Hospital ethics committee (#90457) and was part of a wider clinical trial as recorded on clinicaltrials.com (NCT05847426), which also included infants with SHL. The results for the latter infant population are presented in two companion papers (*Contributions of functional near-infrared spectroscopy to early intervention for infants with hearing loss. II: Aided infants with sensory hearing loss*), evaluating fNIRS for functional aided assessment, and (*Contributions of functional near-infrared spectroscopy to early intervention for infants with hearing loss. III: Infants with a mild bilateral hearing loss*) evaluating fNIRS for decision-making re whether to aid a mild hearing loss.

### Participants

Sixty-one Australian paediatric audiologists were recruited to join an expert panel for this study. For inclusion in the trial, they were required to have at least one year of post-qualification paediatric clinical experience in diagnostics, hearing aid services or cochlear implant clinics. They were randomly assigned to individual anonymised paediatric cases in sub-panels of at least 6 audiologists, with a requirement that they should not be from the same clinic as the assigned infant to ensure anonymity, and that they had clinical experience that matched the clinical pathway stage of the assigned infant. For example, if the infant was already aided, audiologists with hearing habitation experience were assigned to their panel. Similarly, those infants still at the diagnostic stage of their clinical management where assigned audiologists with diagnostic experience. Typically, audiologists contributed to multiple sub-panels. They were provided with an online learning module that introduced the principles of fNIRS and its concepts for its use to assess hearing. The case study information was provided via REDCAP online software, which also collected the responses of the audiologists to the clinical questions. The study was completed independently of the care that the infant received from their own clinical manager.

Fourteen AN case studies were developed for this study. Ten infants (Mean age 6.6 months, range 2 to 21 months) were recruited from local diagnostic clinics and hearing aid services: 9 pre-hearing aid fitting and one post hearing aid fitting. Each infant underwent fNIRS testing as described in the procedures section, and standard audiology results were obtained from the infant’s managing clinic. Three of the 9 unaided infants underwent a second fNIRS test session on a different day using different fNIRS tests, and the two sessions were used to make two different case studies and sent to two different panels. The aided infant was tested in both the aided and unaided condition, providing two cases (aided and unaided with different clinical management questions and different panels). Therefore, there were 13 cases created in the unaided condition and one in the aided condition.

### Procedures

Table 1 shows the standard and fNIRS test results that were presented to audiologist panels in the 14 individual cases for infants with AN.

**Table 1:** Details of standard and fNIRS test results that were presented in each infant case.

| **Study ID** | **Standard tests** | **fNIRS detection test<br>/ba/ or filtered speech sounds** | **fNIRS discrimination test** |
|---|---|---|---|
| **#052** | ABR 90 dBnHL LE&RE<br>ASSR 20-40 dBnHL RE, 10-20 LE<br>CAEP /m/ and /t/ binaural<br>Present at 55, 65 dBSPL binaural | LE&RE /ba/<br>Present at 65dBSPL | LE&RE 65 dBSPL<br>Bee/Ba and Ga/Ba<br>Absent |
| **#056** | ABR absent LE&RE<br>ASSR >80 dBnHL 0.5, 1kHz<br>60-80 dBnHL 2, 4kHz<br>CAEP /m/ binaural absent 75 dBSPL, /t/ present 65 dBSPL | Binaural /ba/<br>Absent 65, 80 dBSPL | Binaural: 65 dBSPL<br>Bee/Ba and Ga/Ba<br>Absent |
| **#058** | ABR absent LE&RE<br>ASSR 70-80 dBnHL LE&RE<br>CAEP /m/ and /t/ binaural<br>present 65 dBSPL, absent at 55 dBSPL | LE: /ba/<br>Absent 35-80 dBSPL | LE: Bee/Ba and Ga/Ba Absent<br>65 & 80 dBSPL |
| **#060** | ABR absent LE&RE<br>ASSR >80 dBnHL 0.5, 1kHz<br>70-80 dBnHL 2, 4kHz<br>CAEP /m/ and /t/ binaural<br>present 65 dBSPL, absent at 55 dBSPL | RE: /ba/<br>Present 80 dBSPL<br>Absent 65 dBSPL | RE: 80 dBSPL<br>Bee/Ba and Ga/Ba<br>Present |
| **#072** | LE&RE<br>ABR abnormal morphology 70 dBnHL<br>ASSR 0.5 kHz >80 dBnHL; 1 kHz 80 dBnHL 2 kHz 55 dBnHL; 4 kHz 50 dBnHL | LE: Filtered sounds<br>1 kHz, Absent 35, 50, 70 dBSPL<br>4 kHz, Absent 35<br>Present 50, 70 dBSPL | LE: 65 dBSPL<br>Bee/Ba and Pa/Ba<br>Absent |
| **#092** | LE&RE ABR 90 dBnHL<br>ASSR RE 20-40 dBnHL LE10-20 dBnHL<br>CAEP /m/ and /t/ binaural<br>Present 65, 55, dBSPL | RE: /ba/<br>Present 80, 65, 50 dBPSPL<br>Absent 35 dBSPL<br>LE: /ba/ Present 65 dBSPL | LE&RE:65 dBSPL<br>Bee/Ba and Ga/Ba<br>all Absent<br>RE 80 dBSPL<br>/Ba/ vs Ga, Tee, Bee, Pa, Ma all Absent |
| **#098** | LE&RE ABR absent<br>ASSR LE present at 70 dBnHL<br>(not threshold) | Binaural /ba/<br>Absent 35, 50, 65 dBSPL<br>Present 80 dBSPL | Not tested |
| **#112** | LE&RE ABR absent<br>LE&RE ASSR absent all 0.5 to 4 kHz | RE /ba/<br>Absent 35, 50, 65, 80 dBSPL | Not tested |
| **#114** | LE&RE Chirp ABR 4 kHz absent | RE /ba/<br>Absent at 65, 80, 95 dBSPL | Not tested |
| **#134** | LE&RE ABR absent<br>LE&RE ASSR 70-80 dBHL | RE /ba/<br>Absent 35, 50, 65, 80 dBSPL | RE 65 dBSPL<br>Tee/Ba, Pa/Ba, Ma/Ba<br>all Absent |
| **#136** | LE&RE ABR absent<br>LE&RE ASSR 80 dBnHL 0.5 to 2 kHz<br>55 dBnHL at 4 kHz | LE /ba/<br>Absent 65, 80, 95 dBSPL | Not tested |
| **#154** | LE&RE ABR absent<br>LE&RE ASSR absent 0.5 to 4 kHz | RE /ba/<br>Absent 35, 50, 65, 80 dBSPL | Not tested |
| **#166** | LE&RE ABR absent<br>ASSR LE: 15, 70, 50, 40 dBeHL at 0.5, 1, 2, 4 kHz respectively<br>ASSR RE: 55, 70, 40, 50, dBeHL at 0.5, 1, 2, 4 kHz respectively | RE Filtered sounds<br>1 kHz Absent 35, 50, 65, dBSPL<br>Present 80 dBSPL<br>4 kHz Absent 35, 50, 65, 80 dBSPL | Not tested |
| **#094** | **Unaided**<br>LE&RE ABR absent<br>LE&RE ASSR >80 dBnHL 0.5, 1kHz<br>70-80 dBnHL 2, 4kHz<br>CAEP binaural /m/ absent 65, 75 dB SPL<br>/t/ present 65 dBSPL<br>**Aided**<br>CAEP binaural /s/ absent 65, 75 dBSPL<br>/t/ absent 65 dBSPL, present 75 dBSPL<br>/g/ absent 65 and 75 dBSPL<br>PEACH (8m) within normal limits | **Aided** 65 dBSPL<br>/ba/ Present | **Aided** 65 dBSPL<br>Ba/Bee Absent<br>Ba/Ga Absent |

RE = right ear; LE = left ear
• All infants were diagnosed with AN via absent/abnormal ABR and present cochlear microphonics and/or otoacoustic emissions at intensities where ABR was absent (not shown on table). All had normal middle ear function on testing days.
• ABR refers to click ABR: Absent ABR means absent at maximum level tested (usually 80 dBnHL)
• dBeHL = estimated hearing level, dBnHL = level relative to normal adult thresholds

#### Standard audiology tests

In the Australian clinics from which the infants were recruited, AN was definitively diagnosed via absence, or abnormal response morphology, of click or chirp ABR with present cochlear microphonics and/or otoacoustic emissions. Additionally, a test battery is usually performed for these infants consisting of ASSR thresholds at frequencies 0.5, 1, 2, and 4 kHz in each ear, and presence or absence of CAEP at 65, 55 or 75 dBSPL with stimuli /m/ and /t/. The latter CAEP tests are carried out with automatic analysis with the HearLab system (Bach et al., 2014). For individual infants in this study, complete test battery results were not always available, as is usually the case for very young infants. After hearing aid fitting, CAEP tests are repeated in the aided condition and a PEACH evaluation (Parents’ evaluation of aural/oral performance in children (Ching & Hill, 2007)) is used to monitor aided progress.

#### fNIRS tests

The NIRScout system manufactured by NIRx company (Berlin, Germany) was used for the fNIRS tests. Each infant was tested in a natural sleep state, and the testing session was completed within their natural sleep cycle (around 40 minutes). A bilateral montage of optodes covering the auditory and prefrontal cortical areas was used and fNIRS data were combined into four regions of interest (left and right auditory and prefrontal) as described in detail in (Lee et al., 2025; Lee et al., 2024). A selection of detection and discrimination tests was carried out either in one or both ears using earphone presentation or binaurally using speaker presentation. Specific tests in each session were selected based on test availability, infant sleep time, and on which test results might be the most clinically relevant given the available standard test results. Test results were either drawn from historical data in our laboratory (with parent consent) or derived from test sessions undertaken during the clinical trial duration.

The fNIRS detection tests used stimulation blocks of duration 5.4 s separated by silence of duration 22-32 s. Blocks were composed of either 12 repeated /ba/ stimuli (as described by Lee et al. (2024)) or 5.4-s of speech or environmental sounds filtered with a third-octave filter centred on 1 or 4 kHz. For the filtered sound detection tests, the stimuli presented in each sound block differed and were randomised between filter frequency (1and 4 kHz) and selected test levels. The aim of using different sounds for each stimulus block was to limit habituation when testing multiple frequencies and levels in the one test run. Each filtered sound block was behaviourally loudness balanced to a calibration warble tone of the same centre frequency. Each detection test was preceded by 5 minutes of silence, the data from which was used to provide “no sound” trials for later statistical signal analysis using an automatic algorithm (McKay et al., 2023) that determined whether a response was present.

The fNIRS discrimination tests used /ba/ as the standard stimulus and at least two contrast stimuli selected from [/tea/, /bee/, /ga/, /pa/, /ma/], as described by Lee et al. (2025). The test procedure was similar to the detection test, except the silence periods were replaced by repeating /ba/ sounds, and each 5.4-s duration stimulus blocks consisted of alternating /ba/ and contrast sound. The contrasts were presented during the test in pseudo-random order. The discrimination test was usually not performed if there was no detection response seen at the same intensity.

The fNIRS raw data was pre-processed as described in detail by Lee et al. (2024) to limit the effect of movement artifacts, remove unwanted physiological responses and to convert raw signals to relative changes in oxygenated and de-oxygenated haemoglobin (HbO and HbR respectively). For the purposes of this study, each detection or contrast stimulus response was considered present or absent using a combination of subjective and objective information. Subjectively, a response was considered “present” if the response waveform’s morphology was consistent with those seen in normal hearing infants (Lee et al., 2025; Lee et al., 2024), behaved as expected for different loudness or strength of contrast, habituated over stimulus trial, and was consistent in morphology in at least two of the four regions of interest. The automatic response detection algorithm as described in (McKay et al., 2023) was also used to objectively assess response presence. In cases where the subjective and objective result differed, the result was marked as “absent” unless the morphology analysis strongly suggested a “present” response as agreed by consensus of the experienced research team.

#### Case preparation

For each case, two subcases were constructed: one containing only standard audiology results (ID coded Mxxx) and one containing both standard and fNIRS test results (ID coded Pnnn). Each of these two linked subcases, using different numerical IDs, were sent to the same panel but with at least two months’ interval between. The panel members were not aware that it was the same infant. Given that they were also receiving a selection of other cases in different subpanels throughout the study period, and that they were not able to download and store case material or their responses when completing their online questionnaire via REDCAP software, the probability of them linking the two subcases with different IDs was limited. The order of receiving the two subcases was balanced so that, for any particular case, half of the audiologist panel received the M subcase first and the other half received the P subcase first. Pairing the two subcases with the same audiologist panel enabled the expected effect of variability in responses due to idiosyncratic differences in clinical judgement between individual audiologists to be limited statistically. For easier reading, in these companion papers, the matched P cases will be identified with the same numerical ID as the M cases (e.g. infant #052 will have two case versions, M052 and P052, although they had different numerical IDs when sent to the panels.)

To limit the number of additional variables affecting decision-making, ensuring that the focus of the audiologists was on the test results only when providing answers, each case was given the same brief history “Assume that the baby is healthy (no other medical conditions), normally developing and lives in an English-speaking family in a metropolitan area in Australia”. This strategy also helped to ensure anonymity and further limited the probability that audiologists would link the two subcases and remember previous answers.

#### Questionnaire and analysis

For the 13 AN unaided cases in this study, answers to the following questions were analysed:

Q1.If this child had hearing aid/s, in your opinion, would they benefit from them? Y/N How confident are you this opinion? Confidence (0-100)
Q2.Assuming that you did recommend hearing aid/s for this child, how confident would you be that your prescribed gains would be optimal for this child? Confidence (0-100)
Q3.Do you think this child would benefit from cochlear implant(s)? Y/N How confident are you this opinion? Confidence (0-100)

Space for optional free-text comments was provided after each question.

Before analysis, confidence ratings for each question were transformed using the arcsine-square-root transformation to reduce floor and ceiling effects. For each case and question, the transformed ratings for each question were averaged across the audiologists in the panel separately for the linked M and P subcases. Single-sided paired t-tests (n = 13) were then performed for each question to test the hypotheses that the confidence ratings were higher in the P surveys compared to the M surveys.

For the infant assessed after hearing aid fitting, the panel was asked two questions about the infant’s aided hearing:

A. Based on all the information provided about how the child hears with their hearing aid, is the hearing aid adequately programmed for the child? Y/N How confident are you of this opinion? Confidence (0-100)
B. Based on all the information provided about how the child hears with their hearing aids, does this child need a referral for assessment of cochlear implant candidacy? Y/N How confident are you of this opinion? Confidence (0-100)

## RESULTS

### Results for 13 unaided infants after diagnostic testing

Table 2 shows the mean and standard deviation (SD) of transformed confidence ratings for each infant and subcase. Table 3 shows the proportions of Yes/No answers for Q1 and Q3 for each infant subcase. For each question, audiologists, on average, answered the question with highly significantly increased confidence when additional fNIRS test results were included.

Q1. If this child had hearing aid/s, in your opinion, would they benefit from them? Confidence with additional fNIRS tests (mean = 53.8) was significantly greater (n = 13, p < 0.003) than confidence when only standard test results were provided (mean = 46.1).
Q2. Assuming that you did recommend hearing aid/s for this child, how confident would you be that your prescribed gains would be optimal for this child? Confidence with additional fNIRS tests (mean = 35.2) was significantly greater (n = 13, p < 0.0001) than confidence when only standard test results were provided (mean = 27.8).
Q3. Do you think this child would benefit from cochlear implant(s)? Confidence with additional fNIRS tests (mean = 51.4) was significantly greater (n = 13, p = 0.004) than confidence when only standard test results were provided (mean = 45.6).

**Table 2.** Numbers of Y/N answers and mean and standard deviation of confidence (in arcsine-square-root degrees) for each infant case and question for the 13 pre-hearing aid fitting cases. 90 degrees represents 100% confidence.

| Study ID | **Q1 Confidence<br>M subcases<br>m (SD)** | **Q1 Confidence<br>P subcases<br>m (SD)** | **Q2 Confidence<br>M subcases<br>m (SD** | **Q2 Confidence<br>P subcases<br>m (SD** | **Q3 Confidence<br>M subcases<br>m (SD)** | **Q3 Confidence<br>P subcases<br>m (SD)** |
|---|---|---|---|---|---|---|
| #052 | 53.0 (27.7)<br>2Y/5N | 60.2 (16.9)<br>3Y/4N | 32.5 (24.1) | 36.0 (27.7) | 52.4 (29.6)<br>3Y/4N | 68.5 (18.1)<br>3Y/4N |
| #056 | 42.3 (12.9)<br>9Y/0N | 45.5 (22.9)<br>3Y/6N | 26.0 (23.7) | 29.7 (21.9) | 41.1 (14.1)<br>8Y/1N | 41.2 (12.8)<br>6Y/3N |
| #058 | 49.1 (18.8)<br>4Y/2N | 60.0 (20.3)<br>3Y/3N | 32.3 (19.4) | 32.5 (26.5) | 48.6 (14.8)<br>3Y/3N | 44.9 (21.3)<br>4Y/2N |
| #060 | 53.4 (8.5)<br>7Y/0N | 58.4 (16.2)<br>7Y/0N | 43.1 (8.9) | 52.9 (10.8) | 49.7 (8.1)<br>3Y/4N | 55.6 (10.4)<br>2Y/5N |
| #072 | 47.3 (11.2)<br>6Y/0N | 65.8 (19.9)<br>6Y/0N | 33.1 (24.3) | 45.5 (24.1) | 38.7 (11.9)<br>3Y/3N | 54.9 (11.7)<br>4Y/3N |
| #092 | 49.0 (19.7)<br>3Y/3N | 46.7 (9.4)<br>5Y/1N | 28.8 (34.2) | 31.5 (33.1) | 48.5 (15.0)<br>3Y/3N | 53.6 (21.6)<br>5Y/1N |
| #098 | 31.1 (18.1)<br>3Y/3N | 49.5 (12.4)<br>6Y/0N | 21.2 (22.1) | 28.6 (18.3) | 37.6 (23.3)<br>2Y/4N | 42.1 (11.6)<br>4Y/2N |
| #112 | 37.5 (13.9)<br>5Y/2N | 49.9 (19.6)<br>2Y/5N | 13.8 (15.7) | 29.1 (19.7) | 48.4 (19.1)<br>3Y/4N | 53.8 (15.7)<br>4Y/3N |
| #114 | 38.9 (10.9)<br>3Y/4N | 48.2 (7.0)<br>4Y/3N | 25.2 (17.9) | 31.3 (10.8) | 41.5 (8.6)<br>4Y/3N | 46.9 (5.5)<br>5Y/2N |
| #134 | 43.3 (15.20<br>5Y/1N | 45.4 (11.4)<br>4Y/2N | 33.5 (14.3) | 39.9 (13.5) | 38.5 (15.6)<br>3Y/3N | 51.9 (17.9)<br>6Y/0N |
| #136 | 57.0 (29.0)<br>2N/4Y | 57.0 (14.0)<br>4Y/2N | 30.5 (23.5) | 37.5 (19.8) | 53.0 (31.3)<br>3Y/3N | 52.8 (16.7)<br>5Y/1N |
| #154 | 50.0 (19.6)<br>2Y/5N | 45.5 (10.0)<br>3Y/4N | 11.1 (4.9) | 25.7 (16.2) | 50.4 (27.5)<br>4Y/3N | 47.8 (13.2)<br>5Y/2N |
| #166 | 47.1 (19.0)<br>5Y/3N | 54.8 (17.1)<br>6Y/2N | 29.8 (18.3) | 37.7 (17.8) | 45.0 (31.9)<br>4Y/4N | 54.0 (15.8)<br>6Y/2N |

Y = Yes answer; N = No answer; m = mean; SD = standard deviation
Q1. If this child had hearing aid/s, in your opinion, would they benefit from them?
Q2. Assuming that you did recommend hearing aid/s for this child, how confident would you be that your prescribed gains would be optimal for this child?
Q3. Do you think this child would benefit from cochlear implant(s)?

In general, however, confidence was low in all cases, particularly so for confidence in being able to predict accurate hearing aid prescription (Q2). There was also a wide variance in confidence levels across audiologists for the same infant and subcase, as illustrated by the SDs and the inconsistent Yes/No answers across audiologists for Q1 and Q3 (Table 2). The variance in confidence ratings due to idiosyncratic audiologist factors was limited statistically by first averaging across audiologists in each panel and then using a paired t-test to compare the matched panel responses, but other variance in confidence across audiologists would occur due to experimental variance in selecting a confidence between 0 and 100, and the underlying general uncertainty of how test results can be interpreted in auditory neuropathy.

### Case study for infant #094 after hearing aid fitting

The audiologist panel for this infant was provided with both aided and unaided standard test results, (see Table 1, last row) and aided fNIRS test results. Overall, standard test results indicated the presence of at least some high-frequency hearing (unaided ASSR thresholds), but with inconsistent and minimal aided and unaided CAEP responses. PEACH evaluation at 8 months showed a score within the confidence limits of normal hearing infants of that age, indicating that the infant is behaviourally aware of sounds and is using the aids. Aided binaural fNIRS testing showed a positive detection response to /ba/ at 65 dB SPL, confirming audibility at this level, but absent discrimination responses. The absence of any discrimination response indicates that the hearing aid may not be enabling language development, at least with its current prescription.

Responses to the two management questions were as follows:

A. Based on all the information provided about how the child hears with their hearing aid(s), is the hearing aid adequately programmed for the child? M094 2Y/5N; P094 1Y/6N Mean raw confidence (SD): M094, 60.7 (28.6); P094, 84.9 (15.8) There was a significant increase in transformed confidence when including fNIRS results (n = 7, p = 0.036)
B. Based on all the information provided about how the child hears with their hearing aid(s), does this child need a referral for assessment of cochlear implant candidacy? M094 5Y/2N; P094 6Y/1N Mean raw confidence (SD): M094, 87 (12.9); P094, 81.1 (15) There was no significant change in average transformed confidence with addition of fNIRS results (n = 7, p = 0.4)

When presented with standard results only most audiologists were of the opinion that the hearing aid program was *not* adequate for the infant. Optional comments indicated the decision of “yes” or “no” was based on PEACH score being in the normal range, or the inconsistent CAEP responses, respectively. With the addition of fNIRS test results (P094), the two who responded “yes” in the M094 survey changed their mind to “no” with high confidence. The absence of discrimination responses also increased the confidence of “no” responders.

## DISCUSSION

Despite a high individual variance in opinions and confidence, a highly significant average improvement in confidence in answering the three clinical questions for unaided infants with AN was found when some fNIRS information was added to the standard audiological information.

### Q1 and Q2: Would a hearing aid be of benefit and can the gains be prescribed accurately?

For an infant with AN, the benefit of a hearing aid (Q1) would depend on the hearing being a) neither profound nor normal and b) not significantly affected by the poor speech discrimination associated with AN. These criteria require diagnostic tests that provide a fairly accurate determination of hearing levels (also influencing Q2) *and* information about how significantly the AN is affecting speech sound discrimination.

In this study, both ASSR and CAEP had been used in clinics to gain some information about hearing levels. However, in AN, an *absent* ASSR or CAEP response does not necessarily indicate that the stimulus was not heard (as may be situation in the aided infant case study, where the present fNIRS detection shows clear audibility at 65 dB SPL despite no CAEP response at that level). It can be assumed however, that a *present* ASSR or CAEP response indicates that the child *can* hear the stimulus at the presentation level, and this information is valuable for at least a first estimate of possible hearing levels. Although there is some indication that CAEP may be relatively reliable for estimating hearing thresholds for infants with AN when present (Cardon & Sharma, 2021), in the Australian protocol CAEP is only presented via HearLab at predetermined conversational levels.

The fNIRS detection tests performed in this study were also largely presented at fixed levels, and, similarly to ASSR and CAEP, a present response indicates that the stimulus was heard at the presentation level. Unlike ASSR and CAEP, however, fNIRS is not affected by temporal synchrony of neural responses, so an absent fNIRS response is more informative than an absent ASSR and CAEP, and means that the hearing threshold is close to, or higher than, the stimulus level. Comparing the ASSR thresholds in this study, when obtained, and the fNIRS detection results, it is evident that the fNIRS results are largely consistent with the ASSR thresholds: i.e. sounds somewhat higher than the ASSR threshold elicited an fNIRS response. An exception to this is infant #136, where there was no fNIRS response to /ba/ at 95 dBSPL despite of ASSR thresholds of 80 dBnHL. This exception could either be due to artifact in the ASSR result due to the high intensity being used (Small & Stapells, 2004), or the ASSR threshold being extremely close to the behavioural threshold (leading to higher likelihood of false positive or negative results). Binaural CAEP responses were obtained in 4 infants and were generally consistent with expectations from the ASSR thresholds, except for infant #058, where CAEP responses were present at a level 15 dB below ASSR thresholds. Left-ear fNIRS responses for the same infant were absent at all tested levels, consistent with the absent ASSR thresholds indicating, perhaps, that the binaural CAEP responses at 65 dB SPL may be false positive responses or due to the right ear.

Although the fNIRS detection test was presented at more than one level in 12/14 cases, at the time of the study we had not yet developed a protocol to predict behavioural thresholds from fNIRS data. It was not surprising then that, although there was a very significant increase in confidence overall in predicting hearing aid prescription gains when fNIRS was included, the mean confidence remained low and the variance across audiologists remained high.

The second factor (apart from hearing thresholds) relevant to Q1 is whether a hearing aid, even if accurately programmed, would allow sufficiently good speech discrimination. There is no currently-used reliable clinical test of speech perception for individual infants. We therefore expected that the fNIRS discrimination tests would help audiologists to better estimate the likelihood of a hearing aid being of benefit. There were several cases in which fNIRS discrimination was absent at a level where detection was present, indicating potential speech discrimination difficulty. An important example is #052 where ASSR data suggested near-normal hearing sensitivity but there were no discrimination responses either at 65 dB SPL, or at even higher levels in a second test session (case #092). On the other hand, present discrimination responses are a positive indicator for potential hearing aid benefit (e.g. #060).

### Q3: Likelihood of benefit from a cochlear implant

We expected this question to be a challenge for audiologists who work in diagnostic settings as, except for infants with severe/profound SHL, they may have less experience in thinking about this question. Many comments for this question reiterated the existing guideline (“Wait till aided behavioural information is available before trying to decide”). For infants with less degree of hearing loss, including those with AN, a decision to refer for implantation is commonly deferred until there is evidence that language development is being significantly impacted with longitudinal hearing aid use. In Australia, the PEACH assessment is monitored after hearing aid fitting to evaluate this development of language (e.g. in #094). However, this test is in danger of being over-interpreted for infants younger than around 12 months of age, especially for infants with AN, as the PEACH questions relevant to very young ages probe the general *awareness* of sounds and amount of device use rather than questioning specific *language* behaviours. Therefore, the PEACH assessment is not suitable for predicting language development outcomes (and therefore potential cochlear implant candidacy) at ages that would enable optimal early intervention, except for infants with a severe/profound loss where the aid is not enabling audibility of all speech sounds.

The fNIRS discrimination test offers an opportunity to gain information relevant to Q3, even before hearing aid fitting. For example, in case #092, where fNIRS discrimination was absent even at high intensities despite at most a mild loss, the information made audiologists more confident that the infant may need referral to assess CI candidacy. Similarly, for the aided case (#094), the absence of aided discrimination responses suggests that a CI might be a better option for this infant. On the other hand, present discrimination responses are a positive sign for potential hearing aid benefit (e.g. #060) and would support continuation of the hearing aid trial.

## General discussion

This study showed that, in principle, information from fNIRS tests can provide vital information that enhances the confidence of audiologists when making managing decisions for infants with AN. This was true even when an extended electrophysiological test battery including ASSR and CAEP was used in the standard diagnostic clinic. In this data set, present ASSR responses helped greatly to determine potential ranges of hearing levels (by rejecting hearing thresholds above the ASSR threshold). In those clinics world-wide where ASSR and/or CAEP are not routinely used, the contribution of fNIRS test results to management decisions would be even more impactful than seen in this study.

However, for fNIRS to be able to provide audiologists with a tool that enables early intervention for AN with a confidence similar to that when managing SHL, fNIRS detection tests must provide at least equivalent accuracy for prediction of hearing thresholds as does ABR in SHL. There are two potential approaches to achieve this aim. First, an fNIRS threshold-seeking test procedure could be used, as is done for ABR or ASSR in SHL. A potential drawback of this method for fNIRS is the relatively rapid habituation of cortical fNIRS responses, which would add complications to a lengthy test procedure if multiple test frequencies were to be tested. The closer to hearing threshold that sounds are presented the more test epochs would be needed to overcome the effects of noise unwanted brain activity, and the more effect of habituation. The second approach is to use fNIRS response features that systematically change with perceived loudness and to construct a psychometric function from which loudness can be extrapolated to hearing threshold. Such systematic effects of sensation level, both in morphology and amplitude have been noted in previous studies (Lee et al., 2024; Shoushtarian et al., 2019; Weder et al., 2020; Weder et al., 2018). Recent pilot data from this second approach (Gao et al., 2026) indicate a proof of principle that fNIRS could be used to estimate hearing thresholds.

Figure 1 shows the aided fNIRS detection response of infant #094 to a 65 dB input, which shows a large negative component. This morphology is associated with sounds of at least conversational level loudness (see Fig. 4 in Gao et al., 2026), thus demonstrating that the aid is providing excellent audibility of speech sounds. However, the absence of any significant aided discrimination responses for this infant is an indication that she is likely to need a cochlear implant referral.

**Figure 1.**
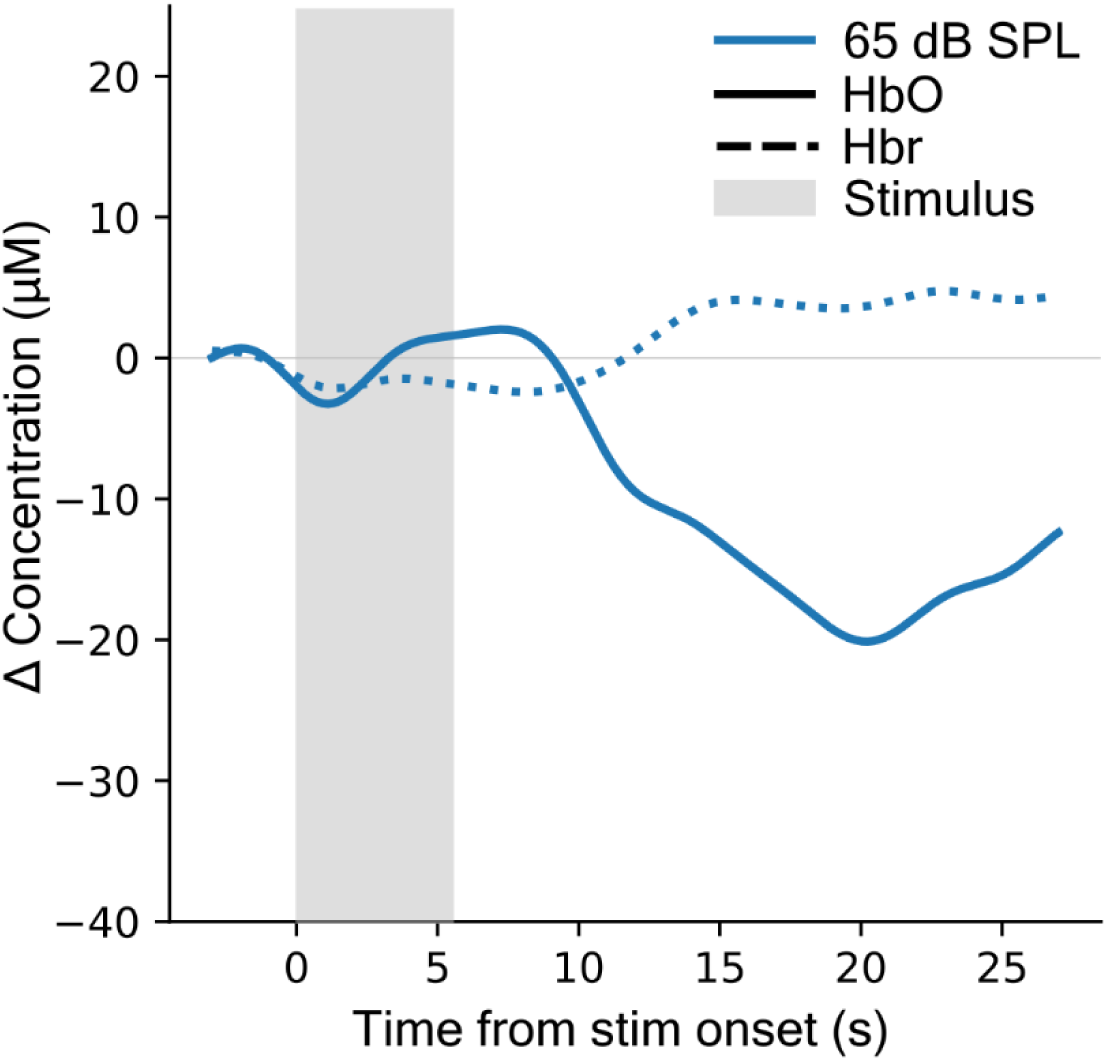
Aided fNIRS detection responses for infant #094 with input signal of 65 dB SPL. Using the loudness estimation model of Gao et al. (2026), infant #094 perceived the loudness of 65 dB SPL input with an estimated equivalent loudness of 70-80 dB SPL, showing very good audibility. However, the absence of any discrimination responses indicates that this infant’s AN is causing a significant difficulty in discrimination and indicating that this infant should be assessed for CI candidature.

The fNIRS discrimination test is important for evaluation of how significantly the AN is affecting speech understanding, and hence the potential language development benefit from using a hearing aid. Different speech contrasts pose different challenges for discrimination, and when tested in infants with normal hearing, evoke responses of different amplitude and morphology (Lee et al., 2025) similar to different intensities in a detection test. In this paper, only presence or absence of discrimination responses were reported to the audiologist panel, enabling only a relative rough idea of the potential benefit of amplification. Further research is needed to make use of the effect of discrimination difficulty on morphology when developing clinical guidelines for how to include consideration of the fNIRS discrimination test results when making clinical decisions.

## CONCLUSIONS

This study showed that, in principle, fNIRS tests of detection and discrimination can significantly increase the confidence of audiologists when making clinical decisions for infants with AN, potentially reducing harmful delays in intervention. Further development of clinical fNIRS test protocols and analysis should aim to provide accurate prediction of hearing levels, which, if available, would reduce time to hearing aid provision and accurate fitting for infants with AN to that currently available to their peers with SHL. Additionally, clinical guidelines will need to be developed for fNIRS discrimination testing and to support earlier referral for cochlear implantation for those in need, instead of waiting for language development to fall significantly behind before referral.

## Data Availability

All data produced in the present work are contained in the manuscript

## ACKNOWLEDGEMENTS

This study was supported by the Victorian State Government via the Victorian Medical Research Acceleration Fund. D. X. Gao was supported by a Garnett Passe and Rodney Williams Memorial Foundation Mid-Career Fellowship. We thank the audiology clinics in Hearing Australia, Royal Children’s Hospital, Royal Victorian Eye and Ear Hospital, and Barwon Health as well as many Victorian diagnostic clinics for their help in recruiting newly diagnosed infants with AN, and the audiologists from around Australia who volunteered to be part of our expert panel. The Bionics Institute acknowledge the support it receives from the Victorian State Government through its operational infrastructure support program.

